# A Survey of Neurosurgeons regarding Practice Patterns and Attitudes in the Management of Antiplatelet-Associated Traumatic Intracranial Hemorrhage

**DOI:** 10.64898/2026.12.03.26369331

**Authors:** Chase Auman, Nicholas Mohr, Sydney Krispin, Jayden Hartl, Eric Kontowicz, Matthew D. Neal, Philip Spinella, Clifton Callaway, Brett Faine

## Abstract

**Background:** Traumatic intracranial hemorrhage (tICH) is a potentially devastating complication of traumatic brain injury, and the clinical benefit of antiplatelet reversal treatments remains uncertain. The objective of this study was to assess academic neurosurgeons’ attitudes towards the use and perceived effectiveness of platelet transfusion and desmopressin (DDAVP) for nonoperative antiplatelet-associated tICH.

**Methods:** We conducted an in-person and electronic survey of academic neurosurgeons at 14 academic medical centers. Questions were developed by a group of clinical and methodology researchers and pilot tested. Survey responses are presented using descriptive statistics.

**Results:** We included responses from 75 neurosurgeons (60% response rate). Of those, 19% of respondents reported “always” administering platelet transfusions to patients on P2Y12 inhibitors, 29% reported administering them “more than 50% of the time,” 36% “less than 50% of the time,” and 16% “never.” For patients taking aspirin, 7% “always,” 21% “more than 50% of the time,” 39% “less than 50% of the time,” and 33% “never” reported administering platelet transfusions. There was wide variation concerning opinions on the effectiveness of platelet transfusion. For patients taking P2Y12 inhibitors, 19% of respondents reported “always” administering DDAVP, 20% reported administering it “more than 50% of the time,” 24% “less than 50% of the time,” and 37% “never.” For patients taking aspirin, 16% “always,” 15% “more than 50% of the time,” 27% “less than 50% of the time,” and 43% “never” reported administering DDAVP. The confidence in the effectiveness of DDAVP was similarly variable. Agreement with clinical practice guideline recommendations for antiplatelet-associated tICH was variable (median 50 mm, IQR 26 mm on 100-mm VAS).

**Conclusion:** Academic neurosurgeons reported high usage of platelet transfusion and DDAVP in the management of nonoperative antiplatelet-associated tICH, with variable levels of confidence in these treatments. Additionally, agreement with current guideline recommendations was widely variable.

**Study type:** Survey

## Background

Traumatic intracranial hemorrhage (tICH) is a frequent and potentially devastating consequence of traumatic brain injury (TBI). The annual number of TBI cases increased by 22% between 1990 and 2021 (1), with older adults particularly susceptible to fall-related TBI (2).

Additionally, antiplatelet therapy use is reported by more than one-third of adults over 40 and over half of adults 80 years and older (3). Antiplatelet therapy may impair hemostasis after injury and increase the risk of hematoma expansion (HE), which has been associated with poor outcomes in tICH (4, 5). Rapid control of bleeding may reduce HE and therefore limit associated morbidity and poor neurologic outcomes. Despite a substantial population at risk, the clinical benefit of antiplatelet reversal in patients with nonoperative tICH remains uncertain (6).

Platelet transfusion and intravenous desmopressin (DDAVP) have been proposed as hemostatic treatments for antiplatelet-associated tICH. Platelet transfusions provide uninhibited platelets that may restore platelet-mediated hemostasis, while DDAVP enhances platelet adhesion through the release of von Willebrand factor and factor VIII and through the promotion of procoagulant collagen-and-thrombin-activated (COAT) platelets (4, 7, 8). However, systematic reviews have identified a lack of definitive randomized trials evaluating the safety and effectiveness of these interventions in tICH (9-12). Interpretation of these studies is limited by observational study design, imprecise evidence of benefit or harm, and heterogeneity in patient population, treatment protocols, and outcome definitions.

Due to limited evidence, the 2024 American College of Surgeons (ACS) guidelines for TBI management do not recommend platelet transfusion or DDAVP administration for antiplatelet-associated TBI in non-operative patients (6). The Association for the Advancement of Blood and Biotherapies (AABB) and International Collaboration for Transfusion Medicine Guidelines (ICTMG) platelet transfusion guidelines also do not recommend platelet transfusion (13). While guidelines recommend against use, contemporary practice suggests that these treatments are still used clinically (14, 15). To understand clinical practice uncertainty, we conducted a survey of neurosurgeons to evaluate attitudes regarding the effectiveness and appropriate use of platelet transfusion and DDAVP in nonoperative antiplatelet-associated tICH. In addition, we assessed clinical equipoise and identified factors relevant to the feasibility and design of a future clinical trial.

## Methods

### Study Design

The study was a cross-sectional survey of neurosurgeons at 14 geographically distributed academic medical centers across the United States (U.S.). Eligible participants included faculty neurosurgeons who treat antiplatelet-associated tICH. This study was determined to be non-human subjects research by our local institutional review board and is reported in accordance with the Consensus-Based Checklist for Reporting of Survey Studies statement (16).

### Survey Development

Three content experts in tICH management developed a survey to assess aspects of care for patients with antiplatelet-associated tICH, including attitudes about evidence supporting platelet transfusion and DDAVP, current practices and influencing factors, and attitudes towards further research to address equipoise. A brief statement regarding current guidelines was included for reference to ensure respondents were informed of current recommendations (6, **Supplemental Appendix 1**). Responses included Likert-style categorical responses and responses indicating agreement with various statements, measured on a 100-mm visual analog scale (VAS), with 0 representing low confidence and 100 representing high confidence. The survey was pilot tested among various groups of physicians, including specialists in trauma surgery, emergency medicine, critical care, and neurosurgery. Based on qualitative pilot feedback indicating that management decisions regarding antiplatelet-associated tICH were frequently deferred to neurosurgery, we elected to focus our survey delivery on neurosurgeons. The final survey was administered to a convenience sample of neurosurgeons at selected sites within the National Institutes of Health-funded Strategies to Innovate EmeRgENcy Care Clinical Trials Network who provide care for patients with antiplatelet-associated tICH. The full survey is included in **Supplemental Appendix 1**.

### Survey Administration and Data Collection

The surveys were administered during neurosurgery departmental faculty meetings between May 2025 and September 2025. A member of the research team attended these meetings either in-person or virtually and provided a paper or electronic survey for participants to complete.

Follow-up emails were sent to attendees by administrators to provide an additional avenue to complete the survey. Data were collected either on paper or online; paper responses were transcribed to the online survey by a research assistant after each site visit (Qualtrics, Inc., Provo, Utah). All responses were anonymous and confidential and able to be accessed solely by research staff.

### Analysis Plan

Summary data are reported as frequencies and percentages, and continuous outcomes are presented as medians and interquartile ranges (IQR). Analyses were performed using available responses for each survey item; no imputation of missing data was performed.

## Results

We received a total of 75 responses from 124 neurosurgeons who were approached across the 14 participating academic medical centers (60% response). All participants were practicing faculty who treat antiplatelet-associated tICH in Level 1 trauma centers.

### Platelet Transfusion

For patients taking P2Y12 inhibitors with tICH not requiring surgery, 19% of respondents reported “always” administering platelet transfusions, 29% reported administering them “more than 50% of the time,” 36% “less than 50% of the time,” and 16% “never.” Respondents reported less frequent administration of platelet transfusions to patients taking aspirin, with 7% “always,” 21% “more than 50% of the time,” 39% “less than 50% of the time,” and 33% “never” **(Figure 1)**. For patients taking any antiplatelet therapy, reported attitudes regarding confidence in the effectiveness of platelet transfusion to improve hemostasis (median: 60 mm; IQR: 35 mm), reduce HE (median: 50 mm; IQR: 35 mm), and improve neurological outcomes (median: 48 mm; IQR: 30 mm) were variable **(Figure 2)**.

**Figure 1.**
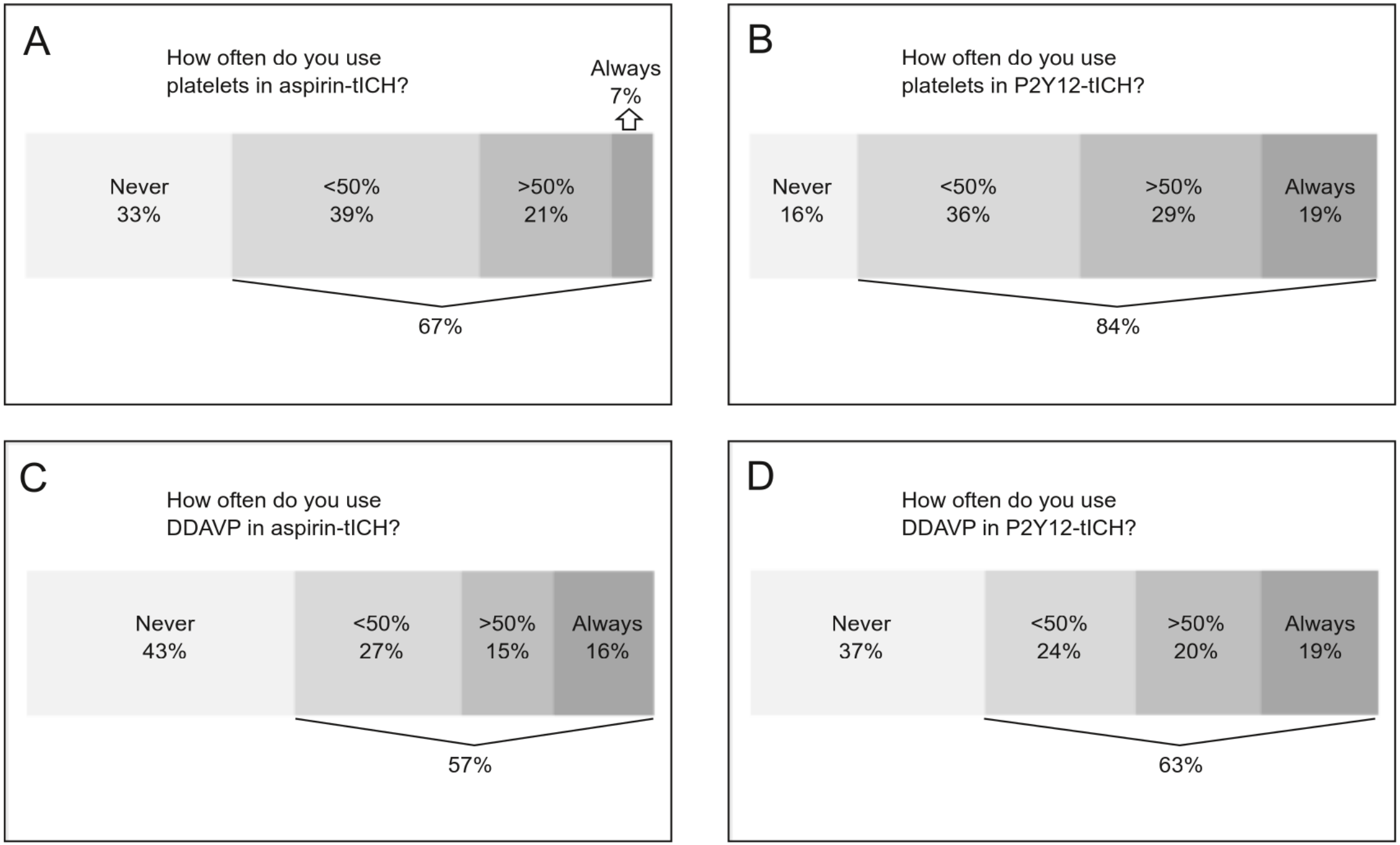
Reported frequency of platelet transfusion and DDAVP administration for nonoperative antiplatelet-associated tICH. Panels show platelet transfusion in patients taking (A) aspirin and (B) P2Y12 inhibitors, and DDAVP administration for patients taking (C) aspirin and (D) P2Y12 inhibitors. Stacked bars indicate the percentage of respondents for each frequency category, while brackets correspond to the proportion reporting any treatment use.

**Figure 2.**
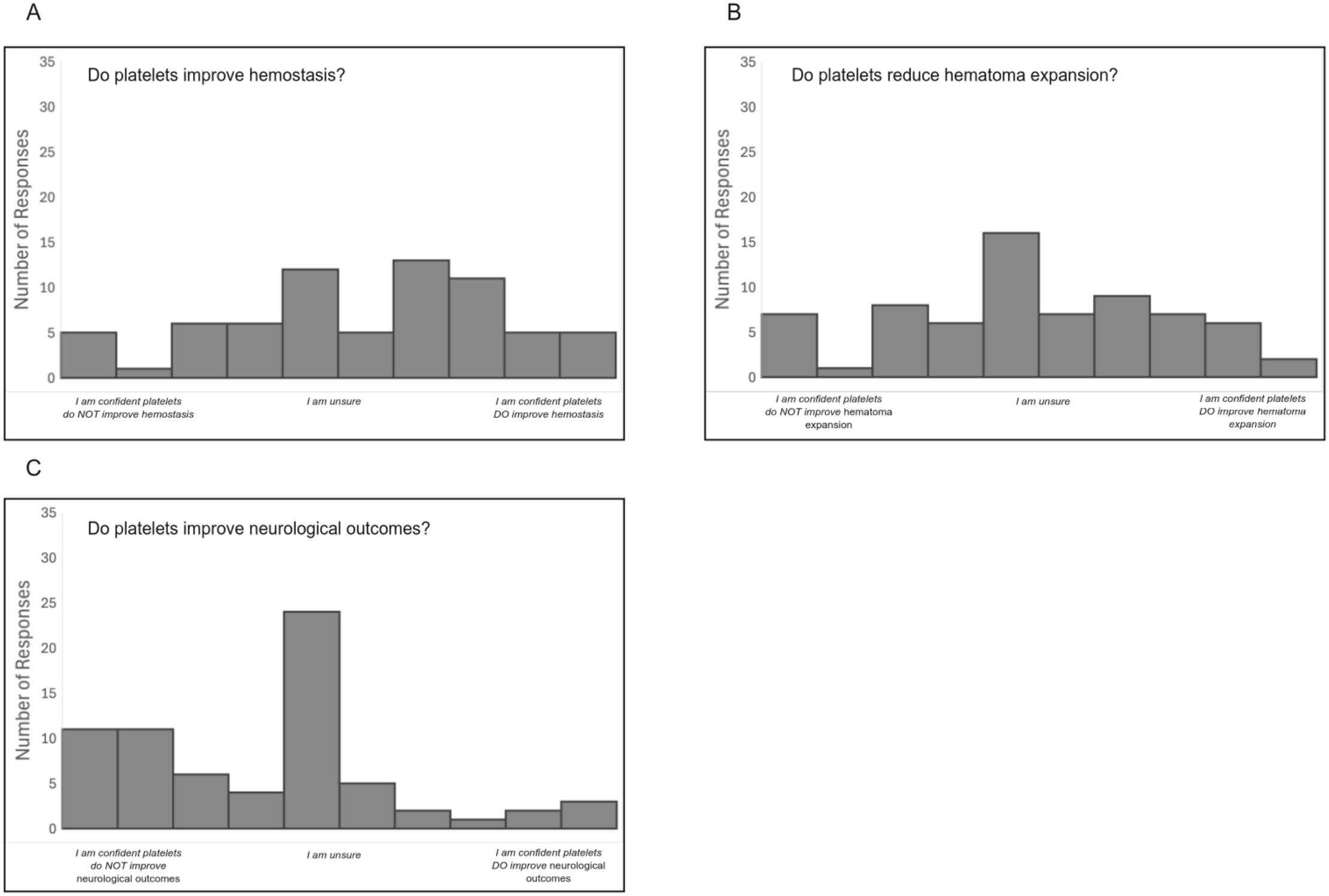
Reported confidence in the effectiveness of platelet transfusion for nonoperative antiplatelet-associated tICH to (A) improve hemostasis, (B) reduce hematoma expansion, and (C) improve neurological outcomes. Responses were measured on a 100-mm VAS, with 0 indicating low confidence, 50 indicating uncertainty, and 100 indicating high confidence. Bars represent the number of respondents within each 10-mm interval.

### DDAVP Administration

For patients taking P2Y12 inhibitors with tICH not requiring surgery, 19% of respondents reported “always” administering DDAVP, 20% reported administering it “more than 50% of the time,” 24% “less than 50% of the time,” and 37% “never.” Respondents reported less frequent administration of DDAVP to patients taking aspirin, with 16% “always,” 15% “more than 50% of the time,” 27% “less than 50% of the time,” and 43% “never” **(Figure 1)**. For patients taking any antiplatelet therapy, reported attitudes regarding confidence in the effectiveness of DDAVP to improve hemostasis (median: 50 mm; IQR: 39 mm), reduce HE (median: 50 mm; IQR: 25 mm), and improve neurological outcomes (median: 50 mm; IQR: 30 mm) were variable **(Figure 3)**.

**Figure 3.**
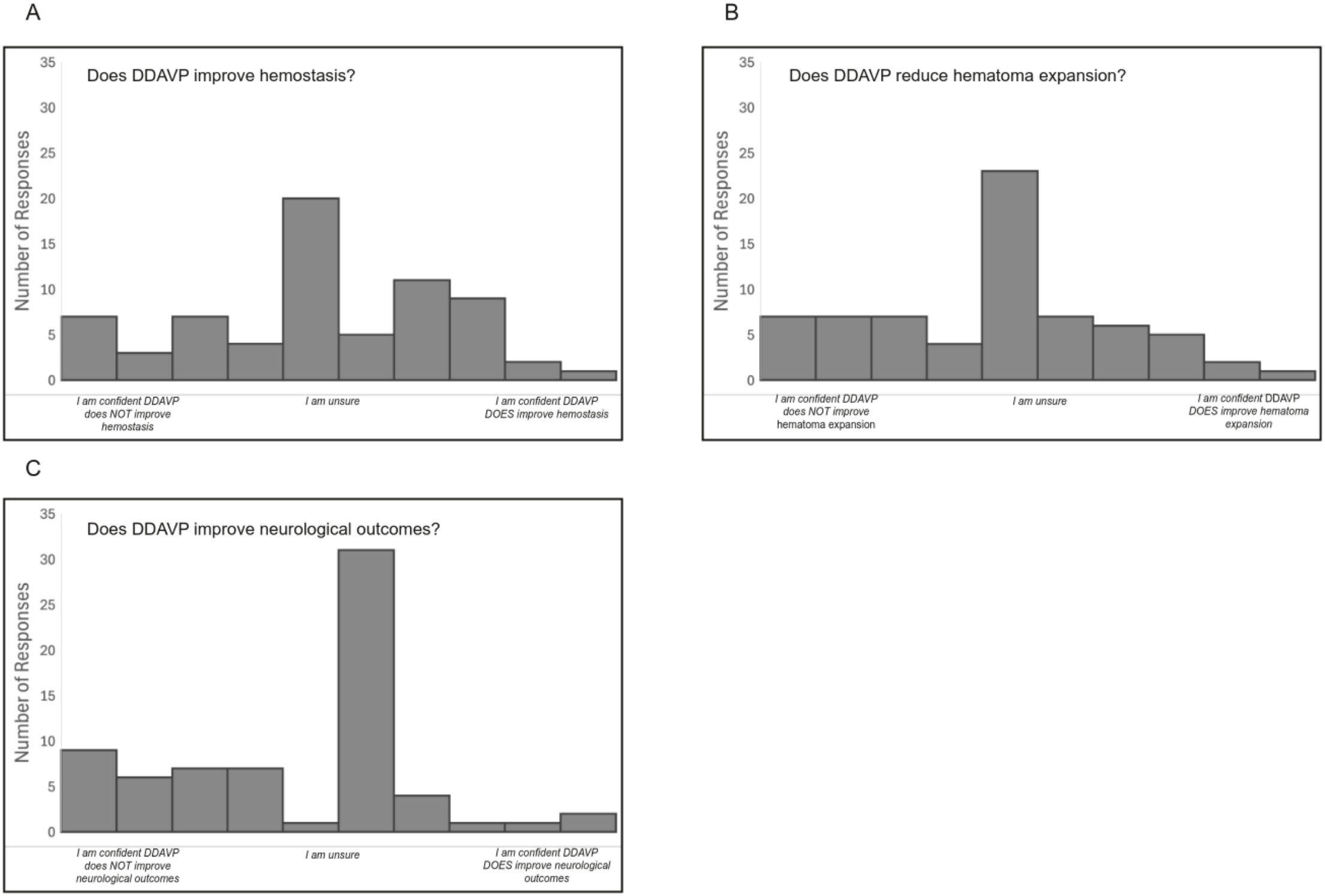
Reported confidence in the effectiveness of DDAVP administration for nonoperative antiplatelet-associated tICH to (A) improve hemostasis, (B) reduce hematoma expansion, and (C) improve neurological outcomes. Responses were measured on a 100-mm VAS, with 0 indicating low confidence, 50 indicating uncertainty, and 100 indicating high confidence. Bars represent the number of respondents within each 10-mm interval.

### Agreement with Guidelines

Agreement with current guideline recommendations varied widely (median: 50 mm; IQR: 26 mm). Responses were distributed broadly across the scale, indicating considerable uncertainty among respondents **(Figure 4)**.

**Figure 4.**
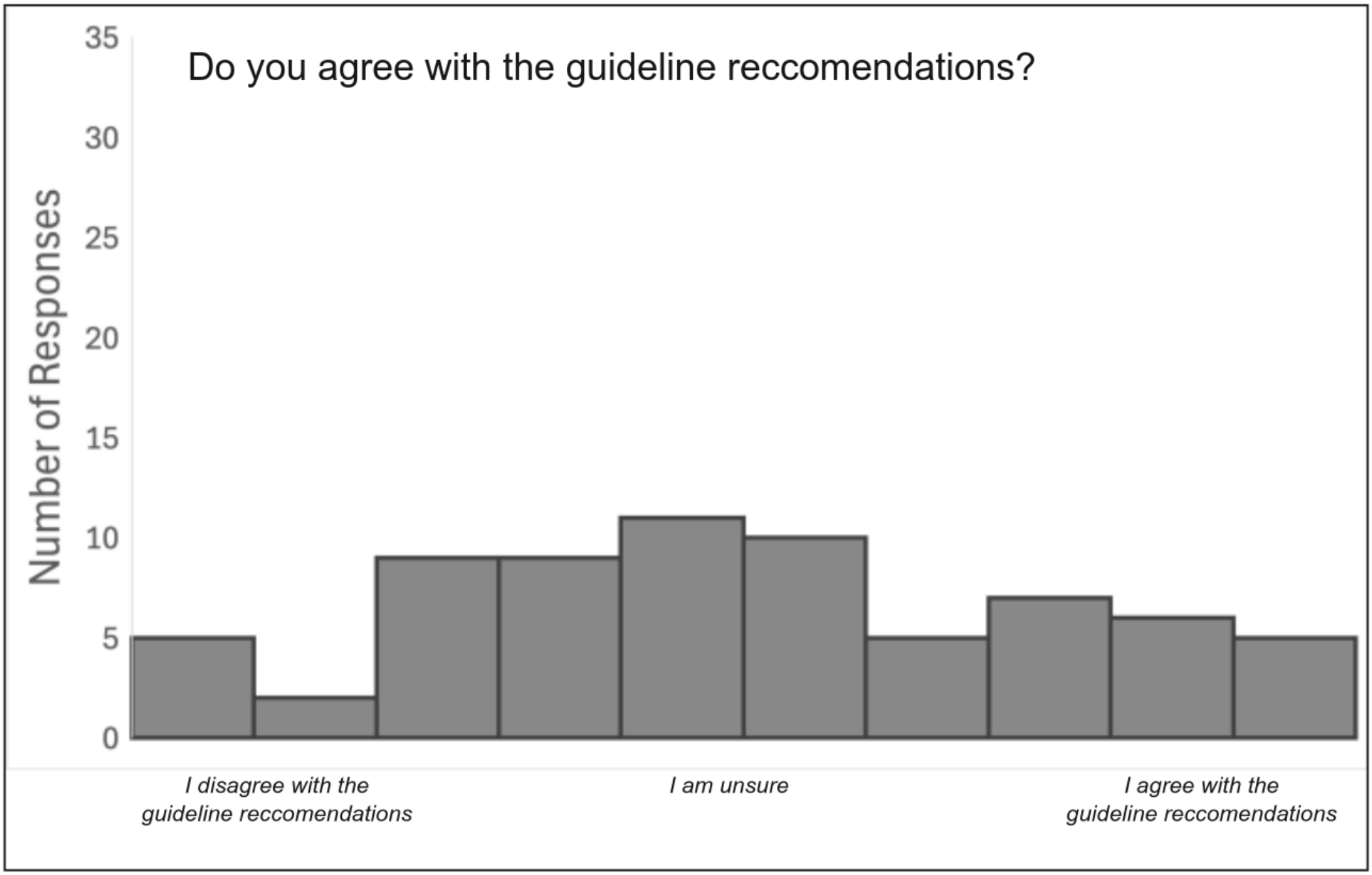
Reported confidence in current guideline recommendations for management of nonoperative antiplatelet-associated tICH. Responses were measured on a 100-mm VAS, with 0 indicating low confidence, 50 indicating uncertainty, and 100 indicating high confidence. Bars represent the number of respondents within each 10-mm interval.

## Discussion

Our survey found that despite limited evidence and guidelines recommending against their use, antiplatelet reversal treatments are commonly utilized by academic neurosurgeons. However, reported use of platelet transfusion and DDAVP varied substantially for nonoperative antiplatelet-associated tICH. Nearly three-quarters of respondents reported continued use of these treatments, while perceptions of their effectiveness in improving outcomes and confidence in current guideline recommendations regarding their use were widespread. These findings suggest ongoing uncertainty and clinical equipoise surrounding the optimal management of antiplatelet-associated tICH, indicating respondents feel that available evidence is inconclusive.

Previous literature has demonstrated substantial variability in current practice regarding treatments for antiplatelet-associated tICH. Ashton et al. (2022) (17) conducted a national email survey of physician specialists in emergency medicine, critical care, neurosurgery and hematology in the United Kingdom and found that most respondents agreed there was insufficient evidence of either harm or benefit to guide platelet transfusion decisions, which was consistent with our findings. However, their survey did not distinguish treatment practices according to preinjury use of aspirin or P2Y12 inhibitors and reported a low overall rate of use of platelet transfusion (21%). In a separate survey conducted by Foreman et al. (2018) (18), practicing neurosurgeons reported a substantially higher rate of both platelet transfusion and DDAVP administration in patients with spontaneous and tICH who were expected to require surgery. Similar to our findings, reversal treatments were administered more often to patients taking P2Y12 inhibitors than aspirin. The higher treatment rates reported by Foreman et al. compared with Ashton et al. may reflect differences in the study population, as Foreman et al. focused on patients requiring operative management, for which guidelines recommended considering these treatments (6, 13). Both studies had relatively low response rates (11% [17] and 15% [18]), raising the concern for nonresponse bias. In addition, Ashton et al. (17) was conducted outside the U.S., limiting generalizability to U.S. practice.

Despite variation in respondent attitudes regarding their clinical utility, platelet transfusion and DDAVP remain commonly used in clinical practice. The concurrent high usage rates and variable confidence illustrate a lack of consensus surrounding the clinical utility of these treatments in nonoperative antiplatelet-associated tICH management, highlighting the need for stronger evidence to guide treatment decisions. Future clinical trials should therefore assess hemostatic outcomes, functional neurological outcomes, and treatment-related adverse events, to clearly establish the benefits and harms of these treatment options. Such evidence could inform treatment recommendations and reduce practice variability.

Our study had several limitations. First, the study was conducted only among neurosurgeons at 14 academic centers. This could limit generalizability to other institutions and practice settings. However, we intentionally selected diverse trauma centers because we felt they represented the range of academic neurosurgery opinions. Second, as this was a self-reported survey, respondents may have reported practices that differ from their actual clinical practice, potentially leading to over- or underestimation of treatment usage rates and confidence in these treatments. Finally, those who responded may be more knowledgeable in tICH management than nonrespondents, potentially leading to nonresponse bias.

## Conclusion

For the non-operative management of patients with antiplatelet-associated tICH, wide variation exists among neurosurgeon practice patterns and attitudes, reflecting continued clinical equipoise. This persistent uncertainty underscores the need for randomized clinical trials to evaluate the safety and effectiveness of antiplatelet reversal treatments.

## Data Availability

All data produced in the present study are available upon reasonable request to the authors.

## Acknowledgements

We would like to thank the University of Iowa Department of Emergency Medicine, the Carver College of Medicine, and the participating facilities.

