## Supplemental Appendix 1 for "A Survey of Neurosurgeons regarding Practice Patterns and Attitudes in the Management of Antiplatelet-Associated Traumatic Intracranial Hemorrhage"

### Demographics

What is your specialty:

- ☐ Emergency Medicine
- ☐ Trauma Surgery
- ☐ Critical Care
- ☐ Neurosurgery

### Clinical Practice

1. Do you routinely administer platelet transfusions to patients on **aspirin** therapy who present with **tICH** and **are not expected** to require a surgical procedure?
   - ☐ Yes, for every patient
   - ☐ Yes, more than 50% of patients
   - ☐ Yes, in less than 50% of patients
   - ☐ No, never

2. Do you routinely administer platelet transfusions to patients on **P2Y12-inhibitor therapy** (e.g., clopidogrel, prasugrel, ticagrelor) who present with **tICH** and **are not expected** to require a surgical procedure?
   - ☐ Yes, for every patient
   - ☐ Yes, more than 50% of patients
   - ☐ Yes, in less than 50% of patients
   - ☐ No, never

3. If you answered yes to question 1 or 2, what factors influence your decision to administer platelets?

   *Instructions: Please indicate the factors that influence your decision to administer platelets.*

   - ________Type of intracranial hemorrhage (e.g., SDH, IPH)
   - ________Size of intracranial hemorrhage
   - ________Baseline GCS
   - ________Likelihood of the patient requiring a neurosurgical procedure
   - ________Type of antiplatelet agent used
   - ________Time since last antiplatelet dose
   - ________Abnormal biomarkers of platelet function (e.g., VerifyNow Aspirin reactivity units(ARU), Platelet reactivity units (PRU), thromboelastography with platelet mapping (TEG-PM])

4. Do you routinely administer **desmopressin (DDAVP)** to patients on **aspirin** therapy who present with **tICH** and **are not expected** to require a surgical procedure?
   - ☐ Yes, for every patient
   - ☐ Yes, more than 50% of patients
   - ☐ Yes, in less than 50% of patients
   - ☐ No, never

5. Do you routinely administer **desmopressin (DDAVP)** to patients on **P2Y12-inhibitor therapy** (e.g., clopidogrel, prasugrel, ticagrelor) who present with tICH and **are not expected** to require a surgical procedure?
   - ☐ Yes, for every patient
   - ☐ Yes, more than 50% of patients
   - ☐ Yes, in less than 50% of patients
   - ☐ No, never

6. <u>If you answered yes to question 4 or 5</u>, what factors influence your decision to administer DDAVP?

   *Instructions: Please indicate the factors that influence your decision to administer DDAVP.*

   ________Type of intracranial hemorrhage (e.g., SDH, IPH)
   ________Size of intracranial hemorrhage
   ________Baseline GCS
   ________Likelihood of the patient requiring a neurosurgical procedure
   ________Type of antiplatelet agent used
   ________Time since last antiplatelet dose
   ________Renal dysfunction
   ________Abnormal biomarkers of platelet function (e.g., VerifyNow Aspirin reactivity units(ARU), Platelet reactivity units (PRU), thromboelastography with platelet mapping (TEG-PM])

7. How do you use platelet function testing (e.g., ARU, PRU, TEG-PM) to guide platelet transfusion and/or DDAVP administration decisions (select only one)?

   ☐ The test must be abnormal before platelets and/or DDAVP are administered
   ☐ Sometimes I don’t wait for the test result before platelets and/or DDAVP are administered
   ☐ I never wait for the platelet function test results to administer platelets and/or DDAVP
   ☐ I do not use platelet function testing.

### Outcomes and Perceptions

**Some clinicians administer platelet transfusions to reverse the effects of antiplatelet agents, aiming to limit hematoma expansion, reduce the need for neurosurgical intervention, and improve patient outcomes in patients with traumatic intracranial hemorrhage. Based on your clinical experience and knowledge, please indicate your level of agreement with the following statements.**

*Instructions: For the following questions, make a vertical line where you agree.*

- Platelet transfusion improves hemostasis in patients with tICH on antiplatelet therapy.

| 0 | 10 | 20 | 30 | 40 | 50 | 60 | 70 | 80 | 90 | 100 |
|---|---|---|---|---|---|---|---|---|---|---|
| Strongly Disagree | | | | | | | | | | Strongly Agree |

- Platelet transfusion reduces hematoma expansion in tICH patients on antiplatelet medications.

| 0 | 10 | 20 | 30 | 40 | 50 | 60 | 70 | 80 | 90 | 100 |
|---|---|---|---|---|---|---|---|---|---|---|
| Strongly Disagree | | | | | | | | | | Strongly Agree |

- The administration of platelets leads to an improvement in neurological outcomes.

| 0 | 10 | 20 | 30 | 40 | 50 | 60 | 70 | 80 | 90 | 100 |
|---|---|---|---|---|---|---|---|---|---|---|
| Strongly Disagree | | | | | | | | | | Strongly Agree |

### Outcomes and Perceptions

**Some clinicians administer desmopressin (DDAVP) to reverse the effects of antiplatelet agents through the release of endogenous von Willebrand factor and Factor VIII, aiming to limit hematoma expansion, reduce the need for neurosurgical intervention, and improve patient outcomes in patients with traumatic intracranial hemorrhage. Based on your clinical experience and knowledge, please indicate your level of agreement with the following statements.**

*Instructions: For the following questions, make a vertical line where you agree.*

- DDAVP improves hemostasis in patients with tICH on antiplatelet therapy.

| 0 | 10 | 20 | 30 | 40 | 50 | 60 | 70 | 80 | 90 | 100 |
|---|---|---|---|---|---|---|---|---|---|---|
| Strongly Disagree | | | | | | | | | | Strongly Agree |

- DDAVP reduces hematoma expansion in tICH patients on antiplatelet medications.

| 0 | 10 | 20 | 30 | 40 | 50 | 60 | 70 | 80 | 90 | 100 |
|---|---|---|---|---|---|---|---|---|---|---|
| Strongly Disagree | | | | | | | | | | Strongly Agree |

- The administration of DDAVP leads to an improvement in neurological outcomes.

| 0 | 10 | 20 | 30 | 40 | 50 | 60 | 70 | 80 | 90 | 100 |
|---|---|---|---|---|---|---|---|---|---|---|
| Strongly Disagree | | | | | | | | | | Strongly Agree |

### Outcomes and Perceptions

The 2024 American College of Surgeons TBI practice guidelines state, “Until more data are available, platelet transfusion and desmopressin **are not recommended** for patients with TBI who are not candidates for an invasive intervention”. Furthermore, the 2025 AABB and ICTMG International Clinical Practice Guidelines state “in adult patients with nonoperative intracranial hemorrhage, including for those receiving antiplatelet agents, the panel **recommends no platelet transfusion** (conditional recommendation; low- to very low–certainty evidence).

*Instructions: For the following questions, make a vertical line where you agree.*

Based on your clinical experience and knowledge, to what extent do you agree with this guideline recommendation?

| 0 | 10 | 20 | 30 | 40 | 50 | 60 | 70 | 80 | 90 | 100 |
|---|---|---|---|---|---|---|---|---|---|---|
| Strongly Disagree | | | | | | | | | | Strongly Agree |

**We are proposing a clinical trial to compare treatment interventions to reverse the effects of antiplatelet treatments. One of the treatment interventions is cold-stored platelets. Cold stored platelets offer several potential advantages over room temperature platelets, including extended shelf life, reduced bacterial contamination, and faster administration because they can be stocked in the emergency department.**

For a proposed clinical trial, the intervention arms will consist of the following:

- Arm 1: No intervention
- Arm 2: Only DDAVP
- Arm 3: Room temperature platelets with DDAVP
- Arm 4: Room temperature platelets without DDAVP
- Arm 5: Cold stored platelets with DDAVP
- Arm 6: Cold stored platelets without DDAVP

Please rank order the following trial comparisons that would be **most likely to influence future clinical practice** (**Please rank each comparison**, 1= most important, 3 least important)

_______Platelet transfusion versus no intervention

_______Cold stored platelet transfusion versus room temperature platelet transfusion

_______DDVAP versus no intervention

Would you be willing to enroll patients in a clinical trial that includes a **no intervention arm**?

☐Yes

☐No

***Thank you for taking the time to complete the survey. Your responses will play a valuable role in helping us refine the design of our proposed clinical trial.***
